# A Coding SNP in TM6SF2 Generates a miR-432-5p Target Site Linking RNA Instability to MASH Pathogenesis

**DOI:** 10.64898/2026.12.29.26371716

**Authors:** Shahrbanoo Keshavarz Aziziraftar, Mohammad Hossein Mehraban, Caitlin Peaslee, Medha Somayaji, Caroline Duwaerts, Dounia Le Guillou, Jacquelyn J. Maher, Aras N. Mattis

## Abstract

Metabolic dysfunction-associated steatohepatitis (MASH) and its associated fibrotic liver scarring and neoplastic risk have a much higher prevalence in patients with specific single nucleotide polymorphisms (SNPs) ^1–3^. TM6SF2 (transmembrane 6 superfamily member 2) rs58542926 was discovered via GWAS as strongly associated with hepatic steatosis, fibrosis, inflammation, and cancer while inversely associated with serum cholesterol and triglycerides ^1^. Overexpression constructs using tumor lines suggested that rs58542926 resulted in TM6SF2 protein instability without affecting mRNA expression. We made MASH patient iPSCs (induced pluripotent stem cells) and differentiated them to iHeps ^4^. Quantification of endogenous RNA in patient-derived heterozygous rs58542926 iHeps showed reduced levels, prompting investigation of RNA instability. rs58542926 converts a G:U wobble at position 4 of the miR-432-5p seed into a Watson-Crick pair, upgrading a non-functional near-match in TM6SF2 exon 6 into a canonical 8mer site. ASO (antisense oligonucleotide) studies quenching miR-432-5p rescued the RNA stability of the variant, restoring its function. We hypothesize that miR-432-5p and TM6SF2 rs58542926 represent a molecular axis connecting risk factors for steatosis, inflammation, fibrosis, and carcinoma.

## Background

### Article

With the global obesity epidemic, metabolic dysfunction-associated steatotic liver disease (MASLD) - formerly non-alcoholic fatty liver disease (NAFLD) - has become one of the most prevalent chronic diseases worldwide, affecting an estimated 38% of the population^5–7^. Roughly 20-30% of MASLD patients progress to metabolic dysfunction-associated steatohepatitis (MASH), characterized by hepatic inflammation that can advance to fibrosis and eventually cirrhosis with an increased risk for hepatocellular carcinoma (HCC) ^8–10^. The prevailing pathogenic mechanism includes insulin resistance, followed by intrahepatic lipid accumulation with a maladaptive hepatic endoplasmic reticulum (ER) stress and oxidative stress response to the lipid overload ^11–13^.

Genome-wide association studies have identified single nucleotide polymorphisms (SNPs) that strongly influence MASLD susceptibility, including progression to fibrosis and HCC ^1,2,14^. Despite this genetic clarity, the molecular mechanisms leading to MASH remain poorly defined and functional therapeutics are critically lacking - to date, two agents have received approval, the thyroid hormone receptor-β agonist resmetirom and the glucagon-like peptide-1 receptor agonist semaglutide, both restricted to non-cirrhotic MASH with stage 2-3 fibrosis and both approved on surrogate histological endpoints ^15,16^. Neither is approved for cirrhosis, and no agent has yet demonstrated a reduction in hepatic decompensation or hepatocellular carcinoma incidence. Among the most prevalent risk variants are *PNPLA3* (patatin-like phospholipase domain-containing protein 3) rs738409 and *TM6SF2* (transmembrane 6 superfamily 2) rs58542926. While mechanisms underlying the contribution of *PNPLA3* rs738409 to MASH are increasingly well-defined ^2,17–20^, a significant gap remains in understanding *TM6SF2* rs58542926. This C>T substitution at coding nucleotide 499 (c.499C>T, p.Glu167Lys) - which, because TM6SF2 is transcribed from the minus strand, corresponds to a G>A change on the mRNA (GAG to AAG) - produces a missense variant reported to reduce apoB lipidation, thereby increasing hepatic intracellular lipid while lowering serum triglycerides (TG) ^1,21^. Cryo-electron microscopy of TM6SF2 and TM6SF2-E167K has since shown that the substitution reduces cholesterol binding and apoB interaction without disrupting the overall protein fold ^22^, indicating a loss of function that is not accounted for by misfolding and leaving the basis of reduced TM6SF2 abundance in carriers unresolved.

Here, we present an alternative mechanism. We found that *TM6SF2* rs58542926 is profoundly unstable at the mRNA level and that this instability arises from the completion of a high-affinity miR-432-5p seed match within exon 6. Antisense oligonucleotide-mediated inhibition of miR-432-5p stabilized *TM6SF2* rs58542926 transcripts and restored lipid secretion, reducing intracellular steatosis (**Figure 1D**). We further hypothesize that this interaction functions as a sequestration-and-decay model in which the completed seed match continuously diverts miR-432-5p to the TM6SF2 coding transcript, reducing the functional RISC-loaded pool available to silence canonical 3’ UTR targets and de-repressing them. This results in downstream consequences including upregulation of de novo lipogenesis and steatosis via IGF2/PI3K/AKT ^23^, increased secretion of pro-fibrogenic interleukin-6 (IL-6), and elevated risk of hepatocellular neoplasia via *Wnt/β-catenin* signaling ^24^. This model predicts that MASH patients with *TM6SF2* rs58542926 harbor altered levels of functionally available miR-432-5p. Moreover, compensatory transcriptional upregulation of miR-432-5p pri-microRNA locus — which also encodes miR-136, a microRNA reported in a single as yet unreplicated study to be associated with MASH ^25^ — would secondarily alter miR-136 levels, broadening the phenotypic impact. MicroRNA-432 therefore represents a direct therapeutic target for *TM6SF2* rs58542926 carriers, acting at a nexus of interconnected genetic risk pathways.

**Figure 1:**
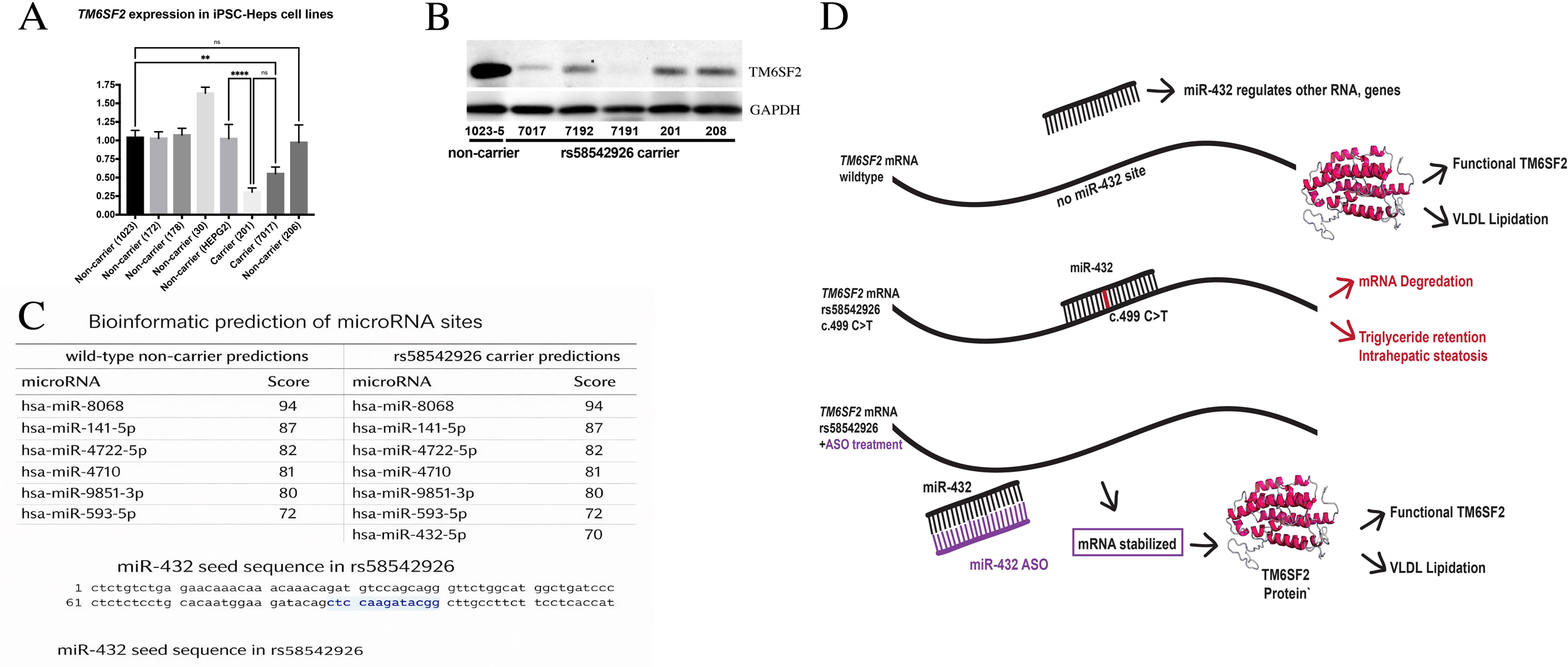
The effects of the TM6SF2 rs58542926 variant on RNA stability, protein expression, and proposed mechanism for therapeutic intervention. (A) Taqman quantitative PCR of *TM6SF2* relative to *GAPDH*. Heterozygous TM6SF2 rs58542926 carrier and multiple non-carrier iHep lines show that *TM6SF2* rs58542926 RNA is destabilized with levels at about half of normal. Expression is also compared to the HepG2 tumor line (non-carrier). (Data are presented as mean ± SD (n = 3 independent differentiations) and analyzed by one-way ANOVA; **p < 0.01; ****p < 0.0001). (B) Western blot of TM6SF2 in iHeps using non-carrier (cell line 1023) versus rs58542926 carriers (cell lines 7017-3, 7129, 7191, 201 and 208). Levels of TM6SF2 protein were reduced in carriers. Blot normalized to GAPDH. (C) Bioinformatic prediction of microRNA binding sites within the coding region spanning 50 bp flanking rs58542926. miRDB predicted six microRNA binding sites at the wild-type sequence; introduction of rs58542926 generated an additional binding site for miR-432-5p (target score 70). The nucleic acid sequencing including the miR-432-5p seed sequence (highlighted) used for miRDB^29^. The 50 bp flanks are genomic sequence; because the variant lies 14 nucleotides from the upstream exon 6 boundary, the 3’ flank extends into intron 5, while the seed site lies entirely within exon 6 and the prediction is unaffected by splicing. The six microRNAs predicted at the wild-type sequence are present in both allele columns and are therefore allele-invariant. (D) Proposed model of miR-432-5p–mediated *TM6SF2* rs58542926 RNA destabilization. From the top: In non-carrier hepatocytes, *TM6SF2* mRNA is translated into functional protein that promotes VLDL lipidation, while miR-432-5p regulates its canonical target transcripts. Middle: The *TM6SF2* rs58542926 variant (c.499 C>T) completes the miR-432-5p seed match within the *TM6SF2* coding sequence, resulting in transcript degradation, impaired VLDL lipidation, triglyceride retention, and intrahepatic steatosis. Bottom: Anti-miR-432-5p ASO sequesters available miR-432-5p, stabilizing *TM6SF2* rs58542926 transcripts and restoring functional protein expression, VLDL lipidation, and hepatocyte lipid homeostasis.

To investigate the variant in a physiologically relevant system, we previously identified patients with severe MASH and reprogrammed their donor cells to induced pluripotent stem cells (iPSCs) ^4,26,27^. Whole-genome sequencing identified several heterozygous carriers of the *TM6SF2* rs58542926 variant, which we confirmed by Sanger sequencing (**S. Figure 1B**). We then characterized endogenous *TM6SF2* expression across multiple iPSC-derived iHep lines, comparing rs58542926 carriers to non-carriers (**Figure 1A**). In contrast to prior reports that described stable mRNA expression and attributed variant phenotypes to protein misfolding and accelerated degradation^1^, we observed a consistent and substantial reduction in endogenous *TM6SF2* transcript levels in carrier iHeps. Consistent with reduced transcript abundance, we also observed decreased TM6SF2 protein in rs58542926 carrier iHeps by western blot (**Figure 1B**).

Having established reduced transcript levels in rs58542926 carrier iHeps, we next sought to identify the mechanism of RNA instability. We systematically evaluated several candidate mechanisms, including alternative splicing, novel RNA secondary structures, new RNA-binding protein motifs, and creation of a novel microRNA binding site. Exon-exon junction PCR revealed no evidence of alternative splicing or exon instability (data not shown), consistent with SpliceAI analysis of rs58542926 (maximum delta score 0.07, below the permissive 0.2 threshold); the variant also neither creates nor destroys a DRACH consensus motif, excluding altered m6A-dependent decay ^28^. Using miRDB with custom analysis parameters ^29^, we identified that the single nucleotide change in rs58542926 introduces a high-affinity binding site for microRNA 432-5p (miR-432-5p), with a target score of 70 (**Figure 1C**). Several features of miR-432-5p biology are relevant to this finding. First, miR-432-5p is scarce in human liver, present at approximately 1.75 reads per million across 79 MASLD biopsies spanning the fibrosis spectrum and some 22-fold below its co-transcribed DLK1-DIO3 locus partners, yet it is genuinely Argonaute-loaded, with 703 reads recovered across 220 million human liver Argonaute-CLIP reads at a locus-mate ratio matching its ratio in total RNA; it is therefore scarce but functionally engaged ^30^, yet its suppression has been documented in hepatocarcinogenesis ^24,31^. Second, miR-432-5p participates in the regulation of Wnt/β-catenin signaling ^24^ and regulation of cell proliferation ^32–34^. Third – and critically for interpreting the existing literature - miR-432-5p expression is severely repressed in hepatoma cell lines including Huh7 and HepG2 ^1,24,35^. This explains why prior studies, which relied on overexpression of *TM6SF2* rs58542926 in these cell lines, failed to detect RNA instability: functional miR-432-5p was reduced from the system used to model the variant ^1,35^. Notably, the original Kozlitina et al. study inferred accelerated degradation of the Glu167Lys protein from CMV-driven, V5-tagged plasmid constructs in Huh7 cells ^1^, and Ehrhardt et al. reported similar findings in Huh7 and HepG2 cells ^35^; however, neither study directly demonstrated protein misfolding nor tested the endogenous locus. Three further points bear on the specificity and interpretation of the prediction.

The six microRNAs predicted at the wild-type sequence are present in both allele columns and are therefore allele-invariant, so they cannot account for a variant-specific phenotype; of these, miR-8068 and miR-4710 have since been retired from miRBase as low-confidence entries and the remainder are undetectable in human liver small-RNA sequencing. Small-RNA analysis of the same biopsies showed a single dominant 5’ isoform (91.3% canonical) and no detectable adenosine-to-inosine editing (1 of 4,282 reads), indicating that the measured abundance reflects one seed-identical species rather than a mixture of seed-shifted isomiRs, which constitute the majority of hepatic microRNA reads ^36^. Finally, miR-432 is itself an established metabolic-disease microRNA: serum levels rise with obesity and type 2 diabetes, and hepatocyte-specific overexpression aggravates hepatic steatosis through PIK3R3/AKT and PIK3R3/PPAR-α signaling ^37^, predicting that the consequences of a newly completed high-affinity site will be greatest in precisely the metabolic context in which MASH arises.

To validate the predicted miR-432-5p binding site, we performed dual-luciferase reporter assays in HEK293 cells (**Figure 2A**). We subcloned the full TM6SF2 3’ UTR (untranslated region), the wild-type (WT) TM6SF2 fragment surrounding E167, the corresponding fragment harboring rs58542926, and positive and negative control sequences into a luciferase reporter construct. Transfection with a negative control (NC) mimic had no effect on any construct. In contrast, the hsa-miR-432-5p mimic repressed luciferase activity from the rs58542926 construct by greater than 60%, approaching the level of repression observed with a positive control containing three tandem perfect complementary sites. The miR-432-5p mimic also produced a mild but statistically insignificant repression of the WT TM6SF2 non-carrier construct (**Figure 2A**) consistent with partial complementarity at the native E167 sequence - the reference allele pairs at six of seven seed positions but carries a destabilizing G:U wobble at position 4, whereas rs58542926 converts that wobble to Watson-Crick and, with an adenosine opposite miRNA position 1, generates a canonical 8mer. No effect on cellular morphology or density was observed across conditions (**S. Figure 1A**). These data confirm that rs58542926 completes a functional, high-affinity miR-432-5p binding site within the TM6SF2 coding sequence.

**Figure 2:**
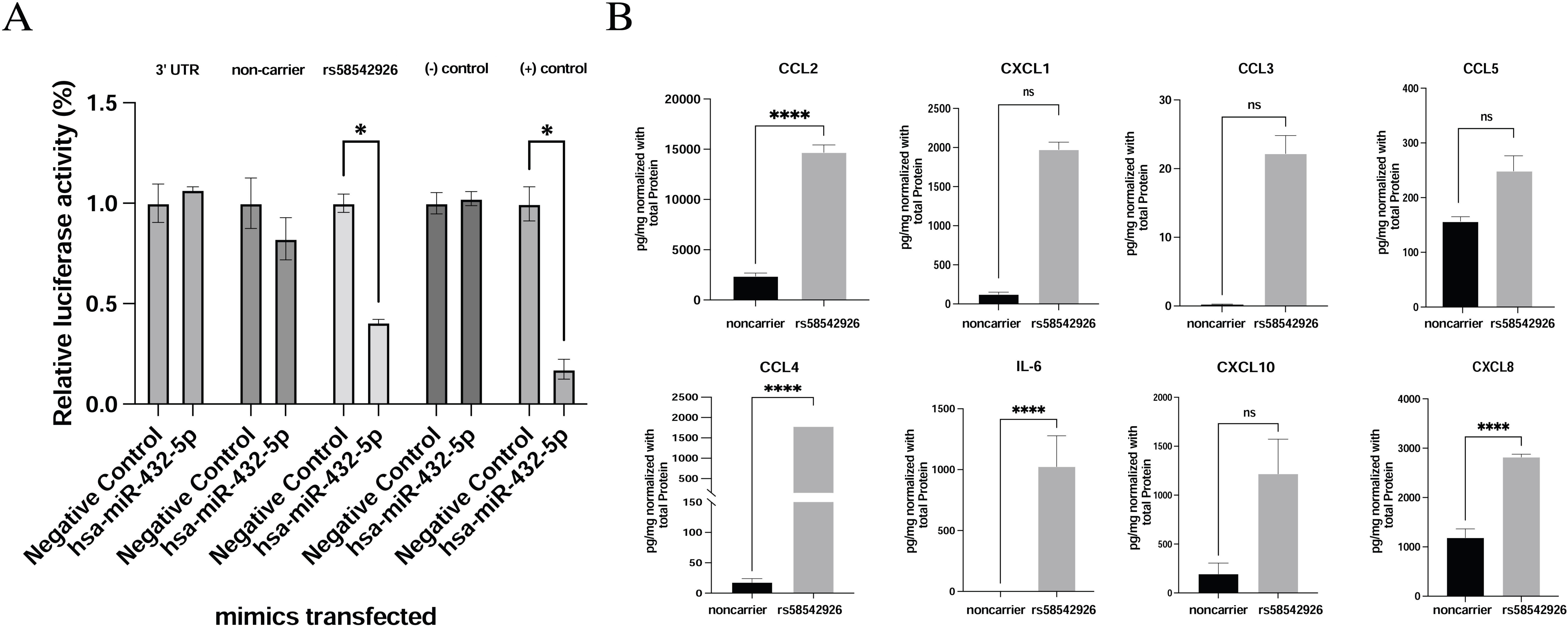
Functional experiments with TM6SF2 rs58542926 (A) miR-432-5p binds the *TM6SF2* rs58542926 exon coding region. Dual-luciferase reporter assay in HEK293 cells. Reporter constructs contained the following inserts: the *TM6SF2* 3′ UTR (3′ UTR), a non-carrier *TM6SF2* fragment spanning the E167 codon (non-carrier), the corresponding fragment harboring rs58542926 (rs58542926), a negative control sequence (NC), or a positive control containing three tandem perfectly complementary miR-432-5p binding sites (PC). Each construct was co-transfected with either mimic negative control (mimic NC) or hsa-miR-432-5p mimic. Relative normalized Renilla luciferase activity is shown. Data are presented as mean ± SD and analyzed by Student’s t-test (n = 3 independent experiments). *p < 0.05; **p < 0.01. (B) ELISA quantification of secreted cytokines and chemokines in conditioned media from non-carrier and rs58542926 carrier iHeps. Analytes included the pro-inflammatory cytokine IL-6; CXC chemokines associated with neutrophil recruitment: CXCL1 (GRO-α), CXCL8 (IL-8), and CXCL10 (IP-10); and CC chemokines associated with monocyte and macrophage recruitment: CCL2 (MCP-1), CCL3 (MIP-1α), CCL4 (MIP-1β), and CCL5 (RANTES). Concentrations are reported in pg/mL normalized with total protein (n = 3 independent differentiations (biological replicates)). Data are presented as mean ± SD and analyzed by Student’s t-test versus non-carrier control. *p < 0.05.

To functionally validate the miR-432-5p interaction with the *TM6SF2* rs58542926, we performed antisense oligonucleotide (ASO) inhibition experiments in iPSCs and differentiated iHeps. Transfection of miR-432-5p ASO into non-carrier iPSCs (iPSC line 1023) produced no significant change in *TM6SF2* expression compared to negative control (**S. Figure 1C**), confirming specificity of the interaction for the variant allele. In contrast, miR-432-5p ASO transfection into rs58542926 carrier iPSCs significantly increased *TM6SF2* expression levels (**S. Figure 1D**) with both graphed on the same axis here (**S. Figure 1E**). Although microRNA target prediction has historically focused on 3’UTRs, direct chimeric ligation mapping in primary human hepatocytes shows coding exons to be the predominant site of Argonaute occupancy, with 60.8% of mapped interactions falling within coding sequence against 29.7% in 3’UTRs, a 2.2-fold enrichment per kilobase after accounting for target space; TM6SF2 itself follows this pattern, with five of its six mapped hepatocyte interactions located in coding sequence, and an independent survey of 146 CLASH datasets reproduces the same bias at 52% ^38–40^; a model of this mechanism is depicted in **Figure 1D**. To confirm strand specificity, we compared the effects of miR-432-5p and miR-432-3p ASOs in carrier iPSCs. Relative to vehicle and negative control, miR-432-3p ASO had no effect on TM6SF2 expression, whereas miR-432-5p ASO efficiently derepressed *TM6SF2* levels (**S. Figure 1F**), confirming the regulatory interaction is specific to the guide strand. Independent sequencing reinforces this: miR-432-3p is present at 1 read in 2.40 billion liver small-RNA reads and 4 reads in 220 million Argonaute-CLIP reads and returns zero ligation-supported interactions across 146 human CLASH datasets, indicating that the 3p arm is effectively absent from the loaded pool rather than merely less active. Because coding-region sites have been reported to repress translation more than they destabilize transcript, we note that the magnitude of reporter repression together with ASO rescue of the endogenous transcript and of protein indicates that both outcomes operate at this site; their relative contribution remains to be resolved.

Several prior studies have examined TM6SF2 function using murine knockout and overexpression models, yielding contradictory results ^41^. Notably, Newberry et al. reported increased steatosis in hepatocyte-specific *Tm6sf2* knockout mice, yet AAV8-mediated delivery of either wild-type *Tm6sf2* or E167K variant rescued the phenotype ^41^ – an observation difficult to reconcile with a protein misfolding model but consistent with our finding that the variant protein retains function when adequately expressed. The incompatibility, however, lies in the target rather than in the microRNA. The miR-432 seed is identical between human and mouse, the four reported nucleotide differences being confined to positions 12, 16, 21 and 22, within the 3’ region that contributes minimally to this site (**S. Figure 1G**). Instead, the murine Tm6sf2 sequence context does not generate a comparable site: mouse residue 167 is a conserved glutamate and the orthologous substitution yields lysine, but the equivalent change produces only a 5/7 seed match against 7/7 in human. A knock-in of the orthologous substitution in mouse would therefore reproduce the amino-acid change without reproducing the regulatory event. The murine orthologue is also annotated mmu-miR-432-3p, the arm designation being inverted relative to human, and both arms are absent from all 35 mouse CLASH datasets, including mouse liver. Together, these observations suggest that conventional mouse models may be inherently unsuitable for studying the miR-432-5p-mediated degradation of *TM6SF2* rs58542926 and may explain the discordant results in the existing literature.

Carriers of *TM6SF2* rs58542926 are strongly predisposed to MASH-associated steatosis, a phenotype we have previously demonstrated in our patient-derived iHep lines ^27^. To determine whether miR-432-5p-mediated suppression of TM6SF2 functionally contributes to lipid accumulation, we generated isogenic stable iHep lines using lentiviral constructs constitutively expressing miR-432-5p ASO or a negative control ASO (**S. Figure 2A and 2B**). Consistent with our earlier findings, *TM6SF2* transcript levels were reduced in the rs58542926 carrier line (201) compared to non-carriers such as line 30 (**S. Figure 2A**). Stable expression of the miR-432-5p ASO restored TM6SF2 levels in carrier iHeps (**S. Figure 2B**). Critically, intracellular lipid accumulation mirrored TM6SF2 expression inversely: the rs58542926 carrier line exhibited elevated steatosis at baseline, and rescue of TM6SF2 expression by miR-432-5p inhibition reduced steatosis, consistent with restored apoB-100 lipidation and enhanced triglyceride and cholesterol secretion (**Figures 3A, 3B, 3C, and 3D**). These results establish a direct functional link between miR-432-5p activity, TM6SF2 transcript abundance, and the steatotic phenotype in rs58542926 carriers.

**Figure 3:**
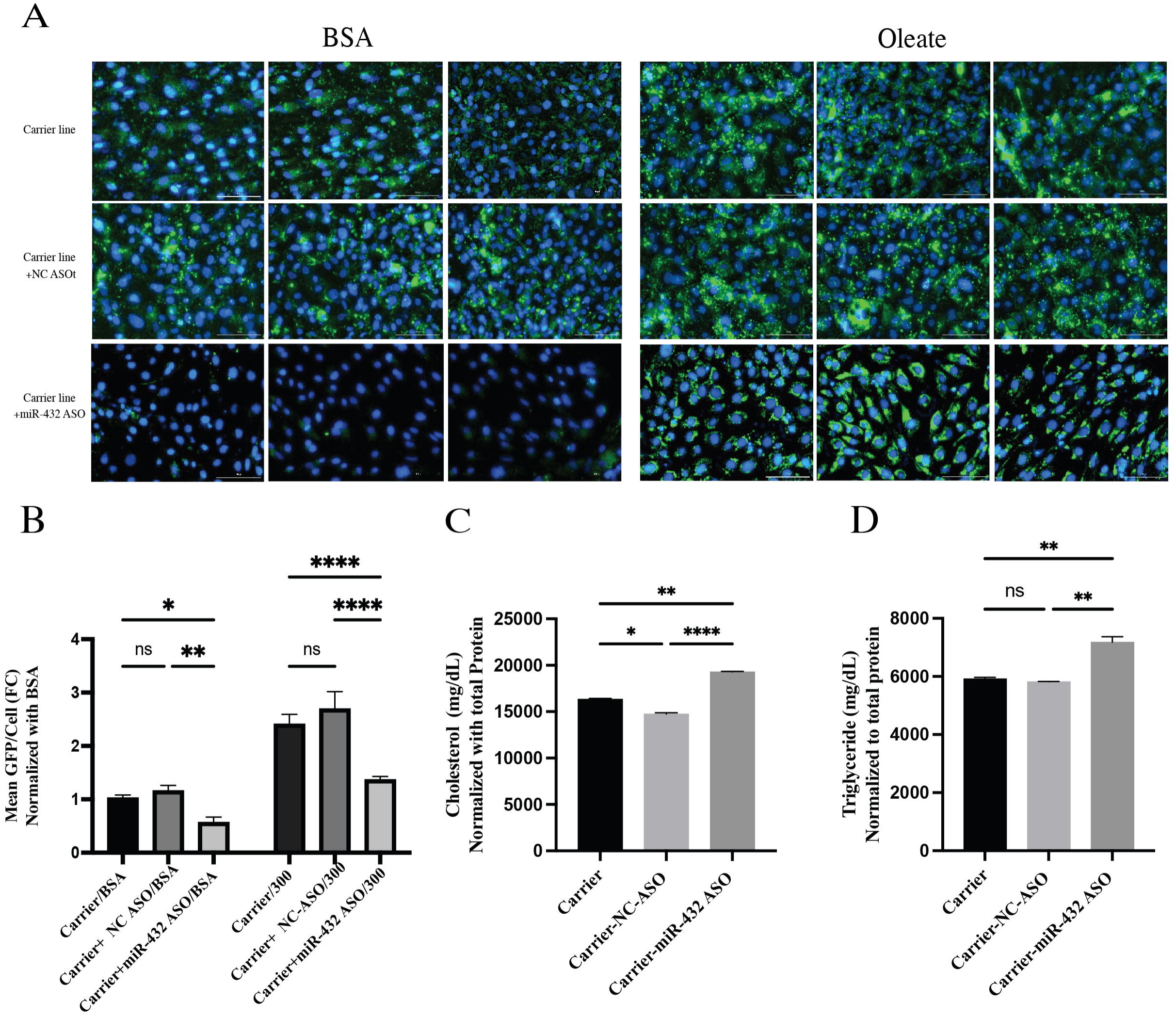
Effect of miR-432-5p modulation on intracellular lipid accumulation and secretion in iHeps. (A) Representative immunofluorescence images of intracellular lipid droplets in iHeps treated with BSA (vehicle control) or 300 µM oleate. Stable iHep lines expressed either negative control ASO (NC ASO) or miR-432-5p ASO. Lipid droplets were visualized with Nile Red (green) and nuclei with Hoechst 33342 (blue). (B) Quantification of intracellular lipid droplet fluorescence from (A). miR-432-5p ASO treatment significantly reduced lipid accumulation in rs58542926 carrier iHeps under both BSA only and oleate challenged conditions compared to NC ASO controls. Carrier denotes rs58542926 heterozygous carrier. Images acquired at 20× magnification and normalized to controls. Data were analyzed (n = 4 per group) by pairwise Student’s t-test and presented as mean ± SD. *p < 0.05; **p < 0.01; ***p < 0.001; ****p < 0.0001. (C) Quantification of cholesterol in iHep conditioned media. miR-432-5p ASO treatment restored cholesterol secretion in rs58542926 carrier iHeps compared to NC ASO controls, consistent with recovery of TM6SF2 expression and function (n = 3 independent differentiations). Data are presented as mean ± SD and analyzed by Student’s t-test. *p < 0.05; **p < 0.01; ***p < 0.001; ****p < 0.0001. (D) Quantification of triglycerides (TG) in iHep conditioned media. miR-432-5p ASO treatment restored TG secretion in rs58542926 carrier iHeps compared to NC ASO controls, consistent with recovery of TM6SF2 expression and function (n = 3 independent differentiations). Data are presented as mean ± SD and analyzed by Student’s t-test. *p < 0.05; **p < 0.01; ***p < 0.001; ****p < 0.0001.

To further exacerbate the steatotic phenotype, we challenged iHeps with 300 µM oleate. Oleate-treated rs58542926 carrier iHeps (7017) demonstrated markedly increased lipid accumulation compared to non-carrier lines (**Figure 3A and 3B**). Importantly, miR-432-5p ASO reduced steatosis in carrier iHeps under both control (BSA vehicle) and oleate-challenged conditions (**Figure 3A and 3B**), confirming that derepression of TM6SF2 expression is sufficient to attenuate lipid accumulation even under lipotoxic stress.

Given the strong inverse relationship between TM6SF2 expression and steatosis, we next asked whether rs58542926 carriers exhibit additional disease-relevant phenotypes. We quantified secreted cytokines and chemokines in conditioned media from carrier and non-carrier iHeps and found that IL-6, CXCL1 (GRO-α), CXCL8 (IL-8), CXCL10 (IP-10), CCL2 (MCP-1), CCL3 (MIP-1α), CCL4 (MIP-1β), and CCL5 (RANTES) were all elevated in rs58542926 carriers (**Figure 2B**). These data indicate that rs58542926 carriers exhibit a baseline pro-inflammatory secretory phenotype, consistent with clinical progression from steatosis to steatohepatitis observed in these patients.

Under normal conditions, miR-432-5p regulates multiple targets including IGF2 and components of the Wnt/β-catenin pathway; however, hepatocytic expression of miR-432-5p is low but critically important ^24,31,33^. In rs58542926 carriers, the variant allele creates a high-affinity binding site that continuously diverts miR-432-5p to degradation of the *TM6SF2* coding transcript. Because hepatocytic miR-432-5p levels are already limiting, this persistent sequestration depletes the functional RISC-loaded pool available to silence canonical 3’UTR targets — a mechanism distinct from classical competing-endogenous-RNA sponging, in which the *TM6SF2* variant transcript both represses and destabilizes the guide rather than merely occupying it. Extended base pairing to the microRNA 3’ end has until recently been considered a defining requirement of target-directed microRNA degradation, but a single site pairing only through a GC-rich seed has now been shown to be sufficient to trigger decay in Caenorhabditis elegans, establishing that extended pairing is not a universal requirement ^42^. Whether the miR-432-5p seed (CUUGGAG, 57% GC) supports an analogous seed-sufficient mechanism at this site in human hepatocytes remains to be tested directly; publicly available ZSWIM8-knockout data show no stabilization of miR-432-5p but derive from cell lines that do not carry rs58542926 and therefore lack the proposed trigger. The net result is de-repression of key miR-432-5p targets including IGF2 (via PI3K/AKT), and Wnt/β-catenin signaling ^24,31^. Over decades, sustained de-repression of these pathways could promote hepatic proliferation and significantly elevate the risk of hepatocellular carcinoma, consistent with clinical trajectory observed in rs58542926 carriers ^43,44^. Therapeutically, the allele-specific and antisense-reversible nature of this interaction points to a strategy that selectively blocks the miR-432-5p-*TM6SF2* rs58542926 interaction, preserving *TM6SF2* expression while restoring miR-432-5p availability to its canonical targets. While CRISPR prime editing could in principle correct the variant, it would require precise editing in virtually all hepatocytes to reduce fibrosis and carcinoma risk — a substantial translational barrier that targeted miRNA inhibition may circumvent. The quantitative plausibility of this model rests on the ratio of microRNA to target sites rather than on microRNA abundance alone. Studies of competing-endogenous-RNA effects in liver have concluded that de-repression requires on the order of 10^5 additional target sites per cell, a threshold largely insensitive to the level of the microRNA ^45^. That estimate, however, was derived for miR-122, among the most abundant microRNAs in any mammalian tissue. Absolute quantification of microRNA and target pools together with Argonaute crosslinking shows that susceptibility is instead governed by the endogenous microRNA-to-target ratio: approximately 3,000 additional high-affinity sites are sufficient to affect active microRNA families with low ratios, whereas abundant families are unaffected by nearly 10,000 added sites ^46^. miR-432-5p occupies the former regime, and the Argonaute-CLIP data above establish that it is active rather than merely detectable, which is the condition that argument requires. A single-copy, high-affinity site in an abundantly transcribed hepatocyte gene is therefore a quantitatively reasonable perturbation for this microRNA, though not for an abundant one.

A transcript-level mechanism does not exclude post-translational contributions, and the two are distinguished by different measurements. The variant protein has recently been reported to be recognized by endoplasmic-reticulum-associated degradation and ubiquitinated by RNF5 ^47^, which would reduce TM6SF2 protein without altering transcript abundance. Our data address the transcript, and the reduction we observe in endogenous mRNA cannot be produced by a degradation pathway acting on the protein. We therefore regard the two as operating in parallel rather than as alternatives, with the variant attacked at both levels.

Several cell-autonomous mechanisms have now been proposed by which TM6SF2 loss of function promotes inflammation and carcinogenesis independently of steatosis, including direct inhibition of IKK-β and consequent restraint of NF-κB-driven IL-6 secretion ^48^ and maintenance of Golgi integrity and cGAS-STING signaling at endoplasmic-reticulum membrane contact sites ^47^. Gene-edited isogenic induced pluripotent stem cell-derived hepatocytes carrying E167K have likewise been reported to show reduced TM6SF2 protein, impaired VLDL secretion and a pro-inflammatory phenotype ^49^, consistent with the secretory profile we observe. Our findings are compatible with these mechanisms and add a distinct element: the inflammatory phenotype here is produced by the variant rather than by gene deletion, arises in patient-derived human hepatocytes, and is reversible by antisense inhibition of a single microRNA.

TM6SF2 rs58542926 is among the most potent genetic risk variants for MASLD and MASH identified to date, affecting obese and non-obese populations ^50^. Initial characterization in tumor cell lines and murine models failed to reveal the underlying mechanism because these systems lacked functional miR-432-5p expression (hepatoma lines) or sufficient miRNA sequence conservation (mouse models). Our findings establish the first mechanism demonstrating that a coding MASLD risk SNP drives disease by completing a microRNA seed match: a single nucleotide change that converts a seed-region G:U wobble to Watson-Crick and thereby redirects miR-432-5p to exonic *TM6SF2* degradation, simultaneously impairing lipid secretion and de-repressing pro-inflammatory and pro-proliferative pathways. This reveals a previously unrecognized class of pathogenic variant - coding SNPs that complete a microRNA seed match within an open reading frame, bypassing canonical 3’UTR regulation. Variants that create illegitimate microRNA target sites are an established, if uncommon, class of causal allele, exemplified by the myostatin 3’UTR mutation underlying ovine muscular hypertrophy ^51^ and, in steatotic liver disease, by an FNDC5 3’UTR polymorphism that alters microRNA binding ^52^; transcripts that sequester a hepatic microRNA from its other targets are similarly precedented, most directly by the HBx-LINE1 chimeric transcript and its depletion of miR-122 ^53^. What has not been described is a common coding variant that combines the two, completing a seed match within an open reading frame so that the transcript both silences the host gene and withdraws the microRNA from its canonical targets. The approved agents for MASH act through metabolic and weight-dependent routes, and in a pre-specified analysis of 738 patients with paired biopsies resmetirom efficacy was not modified by TM6SF2 genotype ^54^, indicating that current therapy does not engage the variant-specific mechanism. Carriers may therefore require a mechanism-matched approach directed at the miR-432-5p-TM6SF2 interaction. Two caveats temper this interpretation. First, while rs58542926 is robustly associated with prevalent steatosis, at-risk MASH and hepatocellular carcinoma in large biobank and meta-analytic cohorts ^55^, the T allele did not influence histological change in the largest series of patients with serial biopsies ^56^. A mechanism whose severity is conditional on miR-432-5p abundance, which itself rises with obesity and diabetes, predicts precisely this kind of heterogeneity and offers a testable explanation for a risk allele with strong cross-sectional and weak longitudinal effects. Second, because fine-mapping at 19p13.11 has in some analyses prioritized neighboring genes over TM6SF2 ^57^, a variant-specific, allele-restricted and antisense-reversible mechanism acting on the TM6SF2 transcript itself provides independent evidence that TM6SF2 is the causal gene at this locus.

## Online Methods

### Cell Culture of iPSCs

The media conditions to maintain human iPSCs have all been previously described ^58^. Cells were grown on growth factor reduced Matrigel Matrix basement membrane (REF 356231, lot 7114006, Corning). For passaging the cells Accutase (StemCell Technologies, Vancouver, BC) was used for 5 min at 37°C and then stopped and pelleted by gentle centrifugation with iPSC media containing 10 µM Y-27632 (Selleckchem, Houston, TX) ^59^. The dissociated iPSCs were seeded in new plates with media containing Y-27632, and after 24 hours replaced with media alone. iPSC media were changed daily. Cells were routinely tested and confirmed negative for Mycoplasma contamination by MycoAlert (Lonza).

### Bioinformatic analysis of microRNA binding

Analysis of TM6SF2 rs58542926 binding by hypothetical microRNAs was carried out by miRDB custom analysis settings and delivery of the non-carrier or rs58542926 carrier flanked by the 50 bases of *TM6SF2* sequence ^29^.

#### Lentiviral constructs and protocol

Lentiviral constructs were designed by our lab and produced by Vectorbuilder. Lentivirus was grown, concentrated and produced by standard techniques in the lab under BUA# BU136778-04.

#### FACS clonal isolation of cells

After lentiviral infection by lentiviral vectors, cells were separated on a FACS AriaII (BD Biosciences) for single cells with clonal outgrowth and/or selection. We then grew out individual clones and confirmed whether any undesired genetic edits were present by Sanger sequencing, RT-qPCR, and additional experiments. Individual clones were isolated by sorting single iPSCs to wells of a 96-well plate precoated with Matrigel with iPSC media containing 10 µM Y-27632 and 2 µM doxycycline. Clonal iPSC isolates were expanded by weekly passaging and standard iPSC culture as described above.

#### iPSC-Heps differentiation

iPSCs were differentiated into iPSC-hepatocytes as previously reported ^4^.

#### Immunohistochemistry and Cell staining

iPSCs and iHeps were fixed and analyzed for antibody staining to confirm differentiation as previously published ^4^. Steatosis was analyzed using Nile Red staining with Hoechst 33342 nuclear staining, and imaged using a Cytation 5 Cell Imaging Reader and quantified as mean GFP fluorescence per cell.

#### RNA isolation, Real-Time PCR analysis, and RNA Sequencing

Total RNA was isolated by Qiagen RNeasy mini kit or Zymo Direct-zol RNA kits. Complementary DNA (cDNA) was synthesized by qScript cDNA SuperMix (Quantabio). Quantitative Real-Time PCR (qRT-PCR) was performed using FastStart Universal SYBR Green, Roche Diagnostics (Indianapolis, IN). Primers were made by IDT. Gene expression was measured using TaqMan probes Hs05650315_s1 and Hs02786624_g1.

#### Luminex ELISA assay

Performed as per manufacturers’ specifications. Briefly, iHep or iPSC supernatant was collected from normalized cell number and analyzed per specification using the ProcartaPlex multiplex assay preconfigured panels (ThermoFisher Scientific).

#### Western blot and analysis

Performed as previously described ^60^. Western blot for TM6SF2 was performed with antibody from Proteintech Cat No. 27671-1-AP (1:200 dilution) and control GAPDH from Cell Signaling mouse monoclonal antibody #97166 (1:1000 dilution).

#### Statistical Analysis

Experiments were run in at least triplicate for each condition. Data variability is represented as standard deviation (SD). Statistical significance was determined using Student’s t-test or ANOVA as appropriate and represented in the figure descriptions (GraphPad Prism, La Jolla, CA).

#### Study Approval

All studies using human stem cell materials were carried out under approval by the University of California, San Francisco, Institutional Review Board (IRB) study approval 10-04393.

## Author Contributions

S.K.A. performed experiments and made figures, M.M. performed experiments and made figures, C.P. performed experiments, M.S. performed experiments, C.D. contributed cell lines, D.L.G. contributed cell lines, J.J.M. helped with the manuscript, A.N.M. conceived of the experiments, made the figures, and wrote the manuscript.

## Data Availability

All data produced in the present work are contained in the manuscript

## Acknowledgements

This study was supported in part by National Institutes of Health (NIH) Grants K08DK098270, R01DK130391, R01DK132129, and RC2DK136052 to ANM, the UCSF Department of Pathology and the UCSF Liver Center (P30 DK026743).

---

**Supplementary Figure 1.**
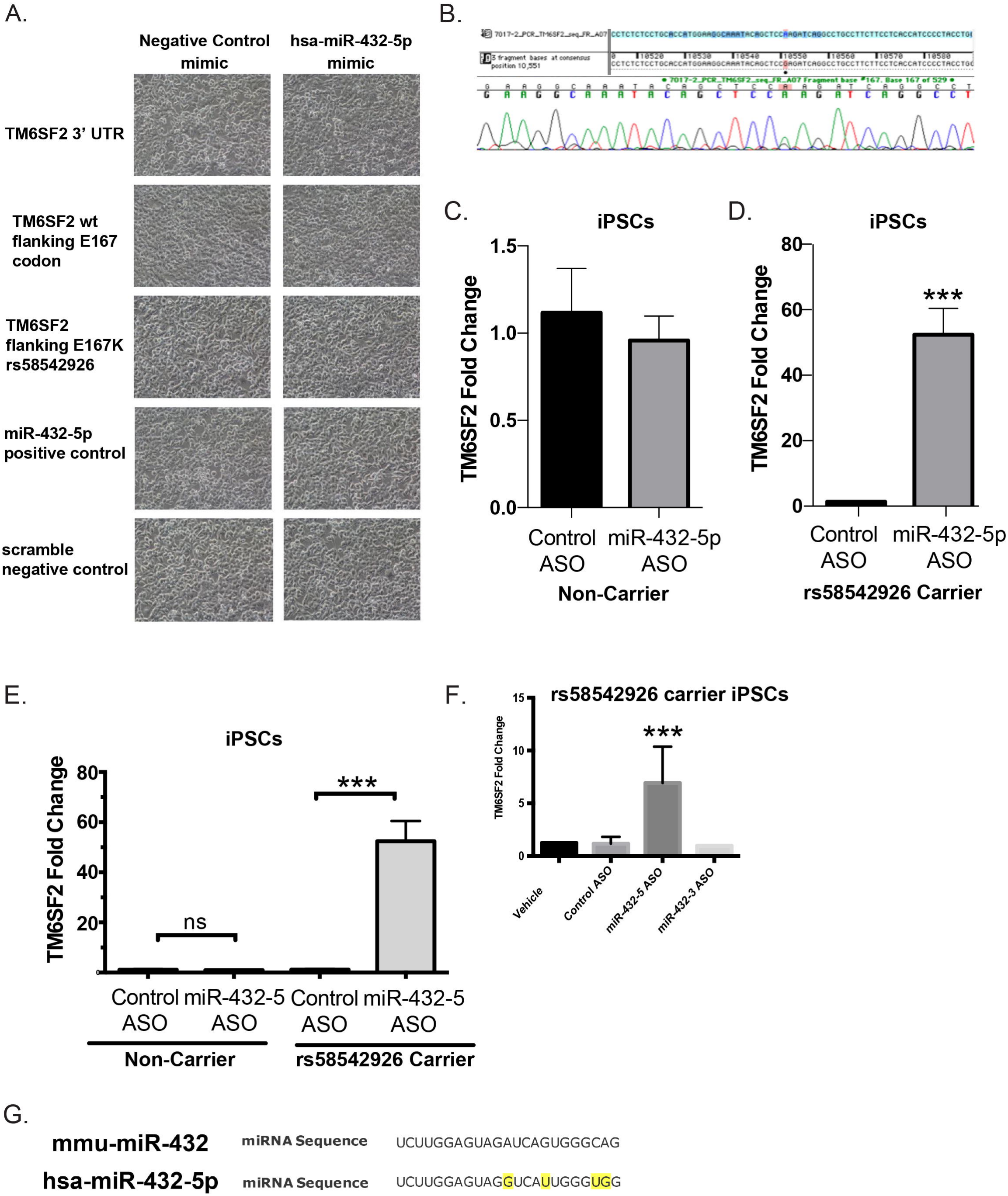
(A) Representative brightfield images of HEK293 cells across all luciferase reporter assay experimental groups post-transfection. No significant differences in cell morphology or density were observed between conditions. (B) Representative Sanger sequencing chromatogram of a TM6SF2 rs58542926 heterozygous carrier confirming the c.499 C>T variant (p.Glu167Lys). (C) qRT-PCR quantification of TM6SF2 mRNA expression normalized to GAPDH in non-carrier iPSCs transfected with negative control ASO or miR-432-5p ASO. No significant difference was observed (n = 4 per group). Data are presented as mean ± SD and analyzed by Student’s t-test. (D) qRT-PCR quantification of TM6SF2 mRNA expression normalized to GAPDH in rs58542926 carrier iPSCs transfected with negative control ASO or miR-432-5p ASO. miR-432-5p ASO reversed the suppression of TM6SF2 transcript levels in carrier cells (n = 4 per group). Data are presented as mean ± SD and analyzed by Student’s t-test. ***p < 0.001. (E) Combined representation of data from (C) and (D) plotted on a single axis to illustrate the carrier-specific effect of miR-432-5p ASO on TM6SF2 expression. (F) qRT-PCR quantification of TM6SF2 mRNA expression normalized to GAPDH in rs58542926 carrier iHeps (line 7017) treated with vehicle, negative control ASO, miR-432-5p ASO, or miR-432-3p ASO. Only miR-432-5p ASO restored TM6SF2 expression, confirming strand specificity of the interaction. Data are presented as mean ± SD (n = 4 per group) and analyzed by Student’s t-test. ***p < 0.001. (G) Sequence alignment of mouse (mmu-miR-432) and human (hsa-miR-432-5p) miR-432 mature sequences. Four nucleotide differences are highlighted (yellow); all lie outside the seed, which is identical between the species. The species difference arises in the target rather than in the microRNA, since the orthologous murine substitution yields only a 5/7 seed match against 7/7 in human, which accounts for species-specific differences in miR-432–TM6SF2 rs58542926 binding and the discordant findings in murine models.

**Supplementary Figure 2.**
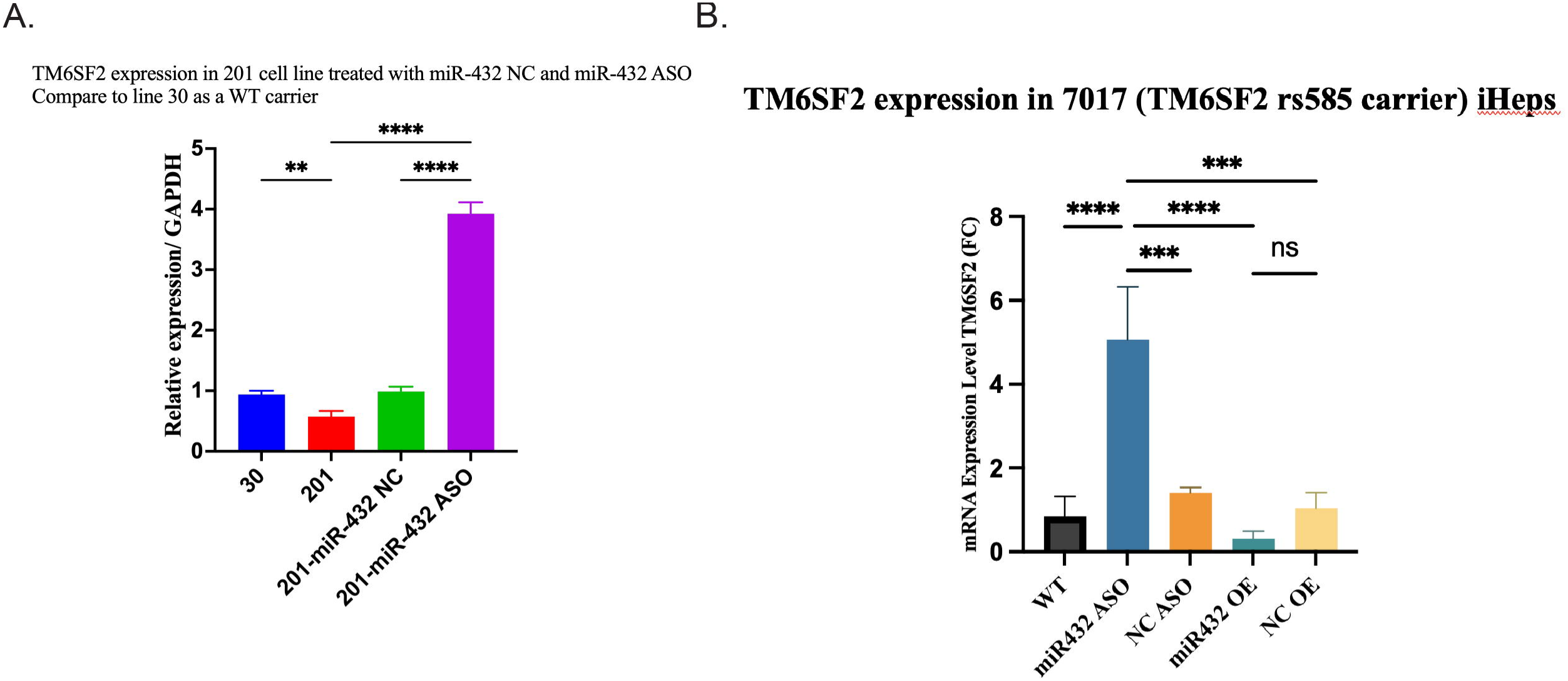
(A) qRT-PCR quantification of TM6SF2 mRNA expression normalized to GAPDH in non-carrier iHeps (line 30) compared to rs58542926 carrier iHeps (line 201) stably expressing no construct, negative control ASO (NC), or miR-432-5p ASO. miR-432-5p ASO restored TM6SF2 transcript levels in carrier iHeps (n = 3 independent differentiations). Data are presented as mean ± SD and analyzed by Student’s t-test. ***p < 0.001; ****p < 0.0001. (B) qRT-PCR quantification of TM6SF2 mRNA expression normalized to GAPDH in rs58542926 carrier iHeps (line 7017) stably expressing no construct (WT), miR-432-5p ASO, or negative control ASO (NC ASO). Lentiviral integration of constructs is described in Methods. miR-432-5p ASO restored TM6SF2 transcript levels in carrier iHeps (n = 3 independent differentiations). Data are presented as mean ± SD and analyzed by Student’s t-test. ***p < 0.001.

## References

1. Kozlitina, J. et al. Exome-wide association study identifies a TM6SF2 variant that confers susceptibility to nonalcoholic fatty liver disease. Nat Genet 46, 352–6 (2014).

2. Romeo, S. et al. Genetic variation in PNPLA3 confers susceptibility to nonalcoholic fatty liver disease. Nat Genet 40, 1461–5 (2008).

3. Chen, Y. et al. Genome-wide association meta-analysis identifies 17 loci associated with nonalcoholic fatty liver disease. Nat Genet 55, 1640–1650 (2023).

4. Peaslee, C. et al. Doxycycline Significantly Enhances Induction of Induced Pluripotent Stem Cells to Endoderm by Enhancing Survival Through Protein Kinase B Phosphorylation. Hepatology 74, 2102–2117 (2021).

5. Lazo, M. et al. Prevalence of nonalcoholic fatty liver disease in the United States: the Third National Health and Nutrition Examination Survey, 1988-1994. Am J Epidemiol 178, 38–45 (2013).

6. Younossi, Z. et al. Global burden of NAFLD and NASH: trends, predictions, risk factors and prevention. Nat Rev Gastroenterol Hepatol 15, 11–20 (2018).

7. Stefan, N., Yki-Jarvinen, H. & Neuschwander-Tetri, B.A. Metabolic dysfunction-associated steatotic liver disease: heterogeneous pathomechanisms and effectiveness of metabolism-based treatment. Lancet Diabetes Endocrinol 13, 134–148 (2025).

8. Cohen, J.C., Horton, J.D. & Hobbs, H.H. Human fatty liver disease: old questions and new insights. Science 332, 1519–23 (2011).

9. Piccinin, E., Villani, G. & Moschetta, A. Metabolic aspects in NAFLD, NASH and hepatocellular carcinoma: the role of PGC1 coactivators. Nat Rev Gastroenterol Hepatol 16, 160–174 (2019).

10. Chalasani, N. et al. The diagnosis and management of nonalcoholic fatty liver disease: practice guidance from the American Association for the Study of Liver Diseases. Hepatology 67, 328–357 (2018).

11. Duwaerts, C.C. & Maher, J.J. Mechanisms of Liver Injury in Non-Alcoholic Steatohepatitis. Curr Hepatol Rep 13, 119–129 (2014).

12. Gentile, C.L., Frye, M. & Pagliassotti, M.J. Endoplasmic reticulum stress and the unfolded protein response in nonalcoholic fatty liver disease. Antioxid Redox Signal 15, 505–21 (2011).

13. Cusi, K. Role of obesity and lipotoxicity in the development of nonalcoholic steatohepatitis: pathophysiology and clinical implications. Gastroenterology 142, 711–725 e6 (2012).

14. Yang, J. et al. PNPLA3 and TM6SF2 variants as risk factors of hepatocellular carcinoma across various etiologies and severity of underlying liver diseases. Int J Cancer 144, 533–544 (2019).

15. Harrison, S.A. et al. A Phase 3, Randomized, Controlled Trial of Resmetirom in NASH with Liver Fibrosis. N Engl J Med 390, 497–509 (2024).

16. Sanyal, A.J. et al. Phase 3 Trial of Semaglutide in Metabolic Dysfunction-Associated Steatohepatitis. N Engl J Med 392, 2089–2099 (2025).

17. He, S. et al. A sequence variation (I148M) in PNPLA3 associated with nonalcoholic fatty liver disease disrupts triglyceride hydrolysis. J Biol Chem 285, 6706–15 (2010).

18. Smagris, E. et al. Pnpla3I148M knockin mice accumulate PNPLA3 on lipid droplets and develop hepatic steatosis. Hepatology 61, 108–18 (2015).

19. BasuRay, S., Smagris, E., Cohen, J.C. & Hobbs, H.H. The PNPLA3 variant associated with fatty liver disease (I148M) accumulates on lipid droplets by evading ubiquitylation. Hepatology 66, 1111–1124 (2017).

20. BasuRay, S., Wang, Y., Smagris, E., Cohen, J.C. & Hobbs, H.H. Accumulation of PNPLA3 on lipid droplets is the basis of associated hepatic steatosis. Proc Natl Acad Sci U S A 116, 9521–9526 (2019).

21. Smagris, E., Gilyard, S., BasuRay, S., Cohen, J.C. & Hobbs, H.H. Inactivation of Tm6sf2, a Gene Defective in Fatty Liver Disease, Impairs Lipidation but Not Secretion of Very Low Density Lipoproteins. J Biol Chem 291, 10659–76 (2016).

22. Hong, S. et al. TM6SF2 is a cholesterol-bound homomultimeric ER membrane protein that binds apoB and is required for bulk lipidation of VLDL. Nat Cardiovasc Res 5, 1476–1488 (2026).

23. Wang, X. et al. Circular RNA TTN Acts As a miR-432 Sponge to Facilitate Proliferation and Differentiation of Myoblasts via the IGF2/PI3K/AKT Signaling Pathway. Mol Ther Nucleic Acids 18, 966–980 (2019).

24. Jiang, N. et al. Downregulation of miR-432 activates Wnt/beta-catenin signaling and promotes human hepatocellular carcinoma proliferation. Oncotarget 6, 7866–79 (2015).

25. Wang, X. & Wang, J. High-content hydrogen water-induced downregulation of miR-136 alleviates non-alcoholic fatty liver disease by regulating Nrf2 via targeting MEG3. Biological Chemistry 399, 397–406 (2018).

26. Esteva-Font, C. et al. Modeling Familial MASH by iPSC-Hepatocytes. medRxiv (2025).

27. Duwaerts, C.C. et al. Induced Pluripotent Stem Cell-derived Hepatocytes From Patients With Nonalcoholic Fatty Liver Disease Display a Disease-specific Gene Expression Profile. Gastroenterology 160, 2591–2594 e6 (2021).

28. Jaganathan, K. et al. Predicting Splicing from Primary Sequence with Deep Learning. Cell 176, 535–548 e24 (2019).

29. Chen, Y. & Wang, X. miRDB: an online database for prediction of functional microRNA targets. Nucleic Acids Res 48, D127–D131 (2020).

30. Tzur, G. et al. Comprehensive gene and microRNA expression profiling reveals a role for microRNAs in human liver development. PLoS One 4, e7511 (2009).

31. Wang, Y., Xu, W., Zu, M. & Xu, H. Circular RNA circ_0021093 regulates miR-432/Annexin A2 pathway to promote hepatocellular carcinoma progression. Anticancer Drugs 32, 484–495 (2021).

32. Yao, J. et al. Effects of miR-432 and miR-548c-3p on the proliferation and invasion of osteosarcoma cells. J BUON 25, 1562–1568 (2020).

33. Zhou, W. & Yang, F. Circular RNA circRNA-0039459 promotes the migration, invasion, and proliferation of liver cancer cells through the adsorption of miR-432. Bioengineered 13, 11810–11821 (2022).

34. Gong, Y. et al. The involvement of the circFOXM1-miR-432-Galpha12 axis in glioma cell proliferation and aggressiveness. Cell Death Discov 8, 9 (2022).

35. Ehrhardt, N. et al. Hepatic Tm6sf2 overexpression affects cellular ApoB-trafficking, plasma lipid levels, hepatic steatosis and atherosclerosis. Hum Mol Genet 26, 2719–2731 (2017).

36. Brion, C. et al. MicroRNA isomiRs reveal novel pathways linked to disease activity and fibrosis in MASLD. Clin Mol Hepatol 32, 706–720 (2026).

37. Wang, C. et al. miR-432 Exacerbates Obesity-Induced Dysregulation of Glucose and Lipid Homeostasis. Diabetes 75, 22–36 (2026).

38. Shang, R., Lee, S., Senavirathne, G. & Lai, E.C. microRNAs in action: biogenesis, function and regulation. Nature Reviews Genetics 24, 816–833 (2023).

39. Nemeth, K., Bayraktar, R., Ferracin, M. & Calin, G.A. Non-coding RNAs in disease: from mechanisms to therapeutics. Nature Reviews Genetics 25, 211–232 (2024).

40. Li, L. et al. CLASHub is an integrated database and analytical platform for microRNA-target interactions. Nat Commun 17(2026).

41. Newberry, E.P. et al. Liver-Specific Deletion of Mouse Tm6sf2 Promotes Steatosis, Fibrosis, and Hepatocellular Cancer. Hepatology 74, 1203–1219 (2021).

42. Grimme, A.L. et al. A lncRNA drives developmentally timed decay of all members of an essential microRNA family. Genes Dev 40, 737–755 (2026).

43. Milano, M. et al. Transmembrane 6 superfamily member 2 gene E167K variant impacts on steatosis and liver damage in chronic hepatitis C patients. Hepatology 62, 111–7 (2015).

44. Bianco, C. et al. Non-invasive stratification of hepatocellular carcinoma risk in non-alcoholic fatty liver using polygenic risk scores. J Hepatol 74, 775–782 (2021).

45. Denzler, R., Agarwal, V., Stefano, J., Bartel, D.P. & Stoffel, M. Assessing the ceRNA hypothesis with quantitative measurements of miRNA and target abundance. Mol Cell 54, 766–76 (2014).

46. Bosson, A.D., Zamudio, J.R. & Sharp, P.A. Endogenous miRNA and target concentrations determine susceptibility to potential ceRNA competition. Mol Cell 56, 347–359 (2014).

47. Heidary Arash, E., et al. TM6SF2 acts at ER membrane contact sites to enable RAB7-dependent endolysosomal VLDL secretion and maintain Golgi structure. Cell Rep 45, 118116 (2026).

48. Zhang, Y. et al. Hepatic TM6SF2 activates antitumour immunity to suppress metabolic dysfunction-associated steatotic liver disease-related hepatocellular carcinoma and boosts immunotherapy. Gut 74, 639–651 (2025).

49. Faccioli, L.A.P. et al. Human-induced pluripotent stem cell-based hepatic modeling of lipid metabolism-associated TM6SF2-E167K variant. Hepatology 82, 638–654 (2025).

50. Luo, F., Oldoni, F. & Das, A. TM6SF2: A Novel Genetic Player in Nonalcoholic Fatty Liver and Cardiovascular Disease. Hepatol Commun 6, 448–460 (2022).

51. Clop, A. et al. A mutation creating a potential illegitimate microRNA target site in the myostatin gene affects muscularity in sheep. Nat Genet 38, 813–8 (2006).

52. Metwally, M. et al. A polymorphism in the Irisin-encoding gene (FNDC5) associates with hepatic steatosis by differential miRNA binding to the 3’UTR. J Hepatol 70, 494–500 (2019).

53. Liang, H.W. et al. Hepatitis B virus-human chimeric transcript HBx-LINE1 promotes hepatic injury via sequestering cellular microRNA-122. J Hepatol 64, 278–291 (2016).

54. Chalasani, N.P. et al. Effects of MASH risk genotypes on resmetirom efficacy in patients with MASH and fibrosis. J Hepatol 86, 37–45 (2027).

55. Huang, H.Y.R. et al. Deep metabolic phenotyping of humans with protein-altering variants in TM6SF2 using a genome-first approach. JHEP Rep 7, 101243 (2025).

56. Vilar-Gomez, E. et al. Genetic and non-genetic drivers of histological progression and regression in MASLD. J Hepatol 84, 502–516 (2026).

57. Piras, I.S., Don, J., Schork, N.J. & DiStefano, J.K. Genetic variants influencing liver fat in normal-weight individuals of European ancestry. JHEP Rep 7, 101453 (2025).

58. Ludwig, T.E. et al. Feeder-independent culture of human embryonic stem cells. Nat Methods 3, 637–46 (2006).

59. Bajpai, R., Lesperance, J., Kim, M. & Terskikh, A.V. Efficient propagation of single cells Accutase-dissociated human embryonic stem cells. Mol Reprod Dev 75, 818–27 (2008).

60. Mattis, A.N. et al. A screen in mice uncovers repression of lipoprotein lipase by microRNA-29a as a mechanism for lipid distribution away from the liver. Hepatology 61, 141–52 (2015).

